# Utility of clinical nanopore long-read whole-genome sequencing for resolving complex genotypes at the *OPN1LW/OPN1MW* paralogous gene cluster

**DOI:** 10.64898/2026.12.11.26370214

**Authors:** Elena Buena-Atienza, Caspar Gross, Jakob Admard, Kevin Achberger, Britta Baumann, Stephan Ossowski, Bernd Wissinger

## Abstract

**Background:** The utility of long-read genome sequencing (lrGS) for variant detection in clinical genetics is increasingly recognized. However, the extent of its added diagnostic value remains incompletely defined. Comparative assessments are commonly performed against short-read genome and exome sequencing. Although lrGS has demonstrated apparent advantages, its accuracy and robustness in technically challenging loci require systematic investigation, through benchmarking with expert-led custom genotyping strategies that represent the gold-standard for the respective clinical indications. Here we evaluated exemplarily the utility of Nanopore lrGS to reconstruct the order and location of disease-linked variants at the complex *OPN1LW/OPN1MW (LW/MW)* gene cluster.

**Methods:** We evaluated the performance of lrGS for ten subjects carrying different types of variants within the *LW/MW* gene cluster, including clinically relevant genotypes causing Blue Cone Monochromacy (BCM) and other *LW/MW* gene cluster-linked disorders. We compared the usage of longer reads (20-40kb) with standard long-read lengths (10-20kb). Beyond genome-wide alignment-based analysis, we evaluated a dedicated phasing analysis to differentiate paralogous gene copies and annotate variants for interpretation. Furthermore, we applied long-read RNA sequencing to identify which gene copies are expressed in human retina and retinal organoids.

**Results:** We corroborated a deletion in a female carrier of BCM and reconstructed gene-copy order in six diagnostic cases with exon 3 haplotypes, hybrid copies or rare variants, as well as in biosamples from a human *postmortem* eye donor and two iPSC-derived retinal organoids. Our approach enabled confirmation or exclusion of LW/MW gene cluster-related molecular diagnoses in all samples. An N50 read length of >20kb and super-accuracy basecalling was beneficial for reconstructing the order of gene copies. By analysing haplotypes of LW and MW transcripts, the lrGS-based array order matched the gradient expression model in the human retina while a skewed overrepresentation of MW transcripts was detected in the retinal organoids.

**Conclusions:** We demonstrate the validity of a lrGS-based phasing approach for gene array reconstruction in previously incompletely characterized complex LW/MW genotypes. Thus, lrGS provides an unprecedented clinical utility for this locus because discrimination and the order of disease-bearing copies is essential for unambiguous diagnosis. Full-length transcript analysis can aid to discriminate LW from MW expression.

## Background

The human *OPN1LW* and *OPN1MW* genes encode the opsin apo-proteins of the visual pigments expressed in the long wavelength sensitive (LW) and middle wavelength sensitive (MW) cone photoreceptors, respectively. *OPN1LW (LW)* and *OPN1MW (MW)* genes localize adjacent to each other in a tandem array manner constituting the *LW/MW* gene cluster on Xq28 [1]. *LW* and *MW* are thought to derive from a duplication of a common single MW-like ancestor opsin gene in the Old-World monkey lineage. Consequently, these paralogs share >98% identity not only in coding but also in intronic and flanking intergenic sequences [2, 3]. In terms of structure, the *LW/MW* gene cluster can be considered as a locus composed of consecutive segmental duplications (SDs) with a unit size of ∼ 39 kilobases (kb). The prototypic configuration comprises a single *LW* gene followed by a single *MW* gene (cluster size ∼ 78 kb). However, the number of gene copies varies – either due to multiplicity of *MW* gene copies and/or additional *MW/LW* hybrid gene copies - with a median copy number of three in the European population, and arrays with up to 14 opsin gene copies reported in the literature [2, 4–7]. The combination of large repeated SD units, variable copy number, hybrid genes and high sequence homology makes the *LW*/*MW* cluster among the most challenging human disease-associated coding loci to resolve.

Sequence variants and rearrangements within the *LW*/*MW* cluster cause a spectrum of visual disorders ranging from red-green dyschromatopsia including protan (OMIM #303900) or deutan deficiency (OMIM #303800) to severe, clinically relevant cone dysfunction disorders such as Blue Cone Monochromacy (OMIM #303700), Bornholm Eye Disease (OMIM %300843) or progressive cone dystrophy (COD5, OMIM #303700). Four main categories of small sequence variants or structural rearrangements are linked to colour vision deficiencies or cone dysfunction/dystrophies: (1) loss of either the *LW* or the *MW* gene copy or the formation of hybrid genes through non-allelic homologous recombination between opsin gene copies frequently associated with dyschromatopsia [1], (2) deletions or complex rearrangements involving the upstream locus control region (LCR), and/or parts of or the entire gene cluster, particularly in BCM [6], (3) small deletions, missense and loss-of-function variants in all or a subset of gene copies [1, 8], and (4) rare combinations of common variants (i.e. haplotypes) in exon 3 of *LW* and *MW* which induce aberrant transcript splicing [4, 9, 10]. Likewise, such spliceogenic haplotypes may be present in all or a subset of gene copies thereby governing the phenotypic outcome.

Expression of the gene copies within the *LW/MW* gene cluster is governed by an upstream enhancer element, the LCR [11]. Notably, the level of expression of opsin gene copies (i.e. the probability that the one or the other gene copy is expressed in a given cone photoreceptor) declines with the distance between the LCR and the proximal promoter sequence of the very opsin gene. Evidence from a limited number of *post mortem* human retinae indicated that essentially only the first two copies closest to the LCR are expressed at a sufficient level (although their relative ratio can vary considerably) to be relevant for the phenotypic outcome [12, 13].

Genetic diagnosis of *LW*/*MW*-linked cone dysfunction, which may involve reduced visual acuity, colour vision deficiency, diminished cone responses in electroretinography recordings and photoaversion behaviour, is challenging given the high *LW/MW* sequence conservation, the presence of *LW/MW* or *MW/LW* hybrid genes at various sites of fusion, the intermixing of variants in exons 3 and 4 between *LW* and *MW* due to gene conversion, and the large size of each SD unit. Due to the strongly selective expression of the proximal copies, the actual order and the position of a mutant gene copy is of utmost importance when three or more gene copies are present and only a subset carry a disease-causing variant. Current state-of-the-art diagnostics with short-read genome sequencing (srGS) fall short to unambiguously assign reads to either *LW* or *MW* or distinguish among multiple copies of the same paralog. Even human genome reference releases differ in *LW/MW* gene cluster composition: GRCh38/hg38 contains a single *LW* followed by three *MW* copies, whereas GRCh37/hg19 and T2T-CHM13/hs1 contain a single *LW* and two MW copies. For the time being this complexity leaves the cluster largely outside routine diagnostic interpretation and testing for *LW/MW*-linked disorders is limited to a few specialized centres using laborious locus-specific approaches, including our own custom workflow (Supplementary Fig. S1). Long-read sequencing offers the potential to solve the diagnostic gap in generating reliable genotype readouts for the *LW/MW* gene cluster. PacBio single-molecule real-time (SMRT) sequencing provides highly accurate reads, typically ∼15 kb, while Oxford Nanopore Technologies (ONT) provides higher flexibility by enabling the generation of very long and ultra-long reads (>30 kb and >100 kb, respectively), but at lower indel accuracy (which however improved through successive basecaller releases).

Haer-Wigman and colleagues proposed a long-read sequencing approach based on high-accuracy PacBio sequencing of specific long-distance PCR (LD PCR) amplicons spanning parts of the *LW/MW* gene cluster [14]. However, our evaluation demonstrated that their approach can produce inconclusive or misleading results in a substantial fraction of routine diagnostic cases [15]. As an alternative, we previously used Cas9-based targeted ONT sequencing to reconstruct a complete 154-kb opsin array from fully spanning ultra-long reads in a colour vision-deficient proband carrying four copies, which conventional genotyping could not resolve [15]. Yet, this approach requires large quantities of ultra-high-molecular-weight DNA and a locus-specific library preparation protocol, both difficult to implement in routine diagnostics.

We therefore pursued to evaluate a non-targeted ONT lrGS strategy suitable for diagnostic workflows. While lrGS improves access to homologous regions compared to srGS, reference-based alignment is still prone to result in ambiguously mapped reads to sites of high sequence similarity or *vice versa* to incorrectly collapse mapping of reads stemming from different sites of high sequence similarity to a single location in the reference. This is particularly prominent for the *LW/MW* gene cluster with high sequence similarity between gene copies, the hybrid copies and interchange of variants between copies, and a very large SD unit. A possible solution is to realign reads against a single representative gene of the family, followed by phasing reads into copy-specific haplotypes [16, 17], as demonstrated for a *SMN1* deletion in a paediatric case of spinal muscular atrophy type 3 [18].

We investigated N50 read lengths and basecalling accuracy sufficiency to establish copy number, physical order and the location of disease-associated variants in complex *LW*/*MW* arrays. We demonstrate the feasibility to reconstruct complex *LW/MW* gene arrays using a dedicated phasing workflow provided either the N50 read length is beyond 20 kb or the basecalling accuracy is optimised using ONT’s super accuracy model. Moreover, we combined LW/MW genomic reconstruction with long-read RNA sequencing (lrRNAseq) in a *post-mortem* human retina and two iPSC-derived retinal organoids, allowing comparison of copy order and expression of LW and MW established from current technologies with the proposed positional gradient of *LW*/*MW* expression [12, 13].

## Methods

### DNA isolation from blood

Genomic DNA was isolated from venous blood samples according to standard salting-out and precipitation or using a semi-automated Chemagen workstation (Revvity chemagen Technologie GmbH, Baesweiler, Germany). For three subjects a high-molecular weight DNA isolation was additionally performed using the Monarch® HMW DNA Extraction Kit for Cells & Blood (New England Biolabs, Frankfurt/Main, Germany).

### DNA and RNA isolation from retinal tissue and organoids

Human iPSC-derived retinal organoids were differentiated as previously described [19]. DNA isolation was performed with Monarch® HMW DNA Extraction Kit for Cells & Blood (New England Biolabs). Post-mortem neural retina was dissected and 1.5 mm punch biopsies were taken using a disposable biopsy punch (Ø 1.5 mm). One punch was used for DNA extraction with Blood&Tissue Kit (Qiagen, Hilden, Germany). RNA was isolated from a second punch using RNeasy micro kit (Qiagen).

### Long-read genome sequencing

Genomic integrity was assessed using pulse-field capillary electrophoresis with the Genomic DNA 165 kb Analysis Kit on a FemtoPulse instrument (Agilent Technologies, Waldbronn, Germany). Quantitation of DNA was done using the dsDNA High Sensitivity assay on a Qubit 3 fluorometer (Thermo Fisher Scientific, Dreieich, Germany) and purity was assessed using a Nanodrop ND-1000 instrument (Peqlab, Erlangen, Germany). A total of either 3 µg or 10 µg of genomic DNA was sheared with Megaruptor 3 (Diagenode, Seraing, Belgium) for the standard read-length protocol and for the modified protocol for longer reads, respectively. For DNA samples isolated applying the Monarch HMW DNA protocol the DNAFluid+ Kit (Diagenode) was used to homogenize the sample and reduce viscosity. Size selection was performed with 0.7x volumes of buffered AMPure beads (Beckman Coulter Life Sciences, Krefeld, Germany) for the standard protocol. Short-Read Eliminator SRE*Kit (PacBio, Munich, Germany) was used for re-processing of available DNA samples previously isolated for which an immediate new HMW DNA extraction was not feasible. For DNA isolated with the Monarch HMW DNA kit, size selection was performed with 3.1x volumes of 35% (v/v) AMPure beads after the homogenization step using the DNAFluid+ Kit. Libraries were prepared with the 1D Ligation SQK-LSK114-XL Sequencing kit (Oxford Nanopore Technologies, Munich, Germany). Library molarity was determined by measuring the library’s fragment size distribution using the Genomic DNA 165 kb Kit on the FemtoPulse instrument and the library concentration using the dsDNA High sensitivity assay on a Qubit Fluorometer. For each single lrGS genome, a single PromethION R10 flow cell was used. A total of 15-20 fmol of each library was first loaded, followed by nuclease washes and re-loading after ∼24h and ∼48h.

### Long-read genome analysis

High accuracy (HAC) and super high accuracy (SUP) basecalling were performed using Dorado (https://github.com/nanoporetech/dorado). Long-read whole genome analysis was performed using the megSAP pipeline (https://github.com/imgag/megSAP)Genome alignment was performed using minimap2 (v2.30), variant calls were generated using Clair3 (v1.2.0). Structural variants were called using Sniffles v2.7.1 [20, 21] and haplotype phasing is performed by longphase. Variant phasing in duplicate gene regions such as *LW/MW* was conducted using Paraphase v3.2.1 (Copyright © 2022, Pacific Biosciences of California, Inc.), performing re-alignment against a single gene template, phasing and total copy number estimation. This Paraphase version is licensed under BSD-3-Clause (https://github.com/PacificBiosciences/paraphase/releases/tag/v3.2.1). Finally, a custom Python script was used for annotation of multi-vcf files for the *LW/MW* gene cluster based on the *LW*-prototypic gene coordinates.

### Long-read RNA sequencing

RNA quality was determined by measuring 260/280 and 230/260 absorbance ratio on a spectrophotometer (Nanodrop ND-1000), RNA concentration using the RNA Broad-Range Assay for Qubit fluorometric quantitation (Thermo Fisher Scientific) and RNA Integrity Number RIN using the Fragment Analyzer RNA kit on an Agilent Fragment Analyzer 5300 (Agilent Technologies). For the retina sample the maximum input possible (200 ng) of total RNA was used whereas 400 ng of total RNA from retinal organoids was used as input for the cDNA-PCR Sequencing (SQK-PCB111-24) protocol with following modifications in the amplification step: 12 cycles of 9 min extension and a final extension step of 10 min. Library molarity was determined by measuring the library’s fragment size distribution using the Genomic DNA 165 kb Kit on the FemtoPulse instrument and the library concentration using the dsDNA High sensitivity assay on a Qubit Fluorometer. An equimolar pool of barcoded libraries was cleaned up with 0.8 × AMPure XP beads. The pool was re-assessed for its quantity and fragment size distribution. 50 fmol of the rapid-adaptor library pools were loaded on PromethION R10 flow cells (FLO-PRO114M) and ran on a PromethION instrument for 72 h or until the majority of the pores were inactive.

### Long-read RNA sequencing analysis

HAC and SUP basecalling were performed using Dorado. Demultiplexing was performed by MinKNOW. For quality control, pycoQC was used and reads were processed with Pychopper. FASTQ files were mapped to the reference human genome (GRCh38) using the minimap2 tool. Variants were visualized with Integrative Genome Viewer (IGV). A dedicated custom analysis was performed as follows: full-length cDNA reads were mapped to the prototypic *OPN1LW* reference transcript sequence (OPN1LW-201, ENST00000369951, 1243 bp) using minimap2 (v2.30, lr:hq preset) with forward-strand mapping enforced and end-bonus scoring to favour full-length alignments. Only primary alignments were retained. Reads were further filtered to those with at least 90% of their length aligned to the reference (≥ 1181 bp), ensuring near-complete transcript coverage. Filtered alignments were coordinate-sorted and indexed using samtools.

### *LW/MW* genotyping protocol

For all 10 proband samples the *LW/MW* gene cluster was genotyped by means of a customized protocol including sequence tagged site (STS) – duplex PCRs, PCR/RFLP assays, Multiplex Ligation-Dependent Probe Amplification (MLPA) using the SALSA X080-B1 Opsin probe-mix (MRC Holland, Amsterdam, The Netherlands), qPCR, long-distance PCR amplification and subsequent restriction enzyme digestion or Sanger sequencing of nested amplified products of exon 2, 3, 4 and 5, as previously described [15]. The analytical path decision tree of the protocol is depicted in Supplementary Figure S1.

## Results

### Long-read Genome data quality and characteristics

lrGS was performed for ten subjects generating a total of sixteen datasets. For blood samples from six subjects carrying putative and known disease-associated variants, lrGS with both standard (STD) and extended longer read lengths libraries (LRL) were performed for direct comparison. One additional clinical blood sample and one human *post mortem* donor retina sample were analysed only with STD because of limited DNA quality and quantity. Two human donor iPSC-derived retinal organoids were analysed with LRL only. The eight STD datasets had a mean N50 read length of 16.3 kb, mean genome coverage of 39X and mean median LW/MW depth of 62X when aligned to a single prototype opsin gene reference. The eight LRL datasets yielded a mean N50 of 33.8 kb, mean genome coverage of 48X and mean median locus depth of 70X. Table 1 details sample sources, DNA isolation and sequencing metrics. As expected, longer reads improved genome-wide phasing, with 6x larger phasing blocks and 4x fewer blocks overall (Supp. Fig. S2), without sacrificing read depth.

**Table 1.** Long-read Genome Sequencing QC metrics.

| **Subject / Case<sup>§</sup>** | **Source** | **DNA Isolation<sup>\$</sup>** | **Processing Method** | **N50 read length (kb)** | **Genome Depth** | ***LW/MW* Region Median Depth** |
|---|---|---|---|---|---|---|
| **1** | Blood | A | STD | 16 | 28 | 40 |
|  |  |  | LRL | 22 | 31 | 41 |
| **2** | Blood | B | STD | 15 | 35 | 52 |
|  |  |  | LRL | 21 | 32 | 46 |
| **3** | Blood | B | STD | 21 | 33 | 65 |
|  |  | C | LRL | 40 | 56 | 109 |
| **4** | Blood | A | STD | 18 | 40 | 62 |
|  |  | C | LRL | 41 | 55 | 82 |
| **5** | Blood | B | STD | 20 | 43 | 58 |
|  |  | C | LRL | 38 | 53 | 68 |
| **6** | Retinal Tissue | D | STD | 12 | 40 | 77 |
| **7** | Retinal Organoid A | C | LRL | 35 | 48 | 77 |
| **8** | Retinal Organoid B | C | LRL | 37 | 41 | 74 |
| **9** | Blood | A | STD | 13 | 43 | 70 |
|  |  | C | LRL | 36 | 58 | 60 |
| **10** | Blood | E | STD | 15 | 50 | 71 |

<sup>§</sup> probands or families described in prior publications: 1 – #19512/BCM 96 (Wissinger et al. 2022), 2 - #16874/BCM 72 (Buena Atienza et al. 2016), 3 - #13834 (Fig.3 in Wissinger et al. 2024), 5 – affected nephew of #3327/BCM 308 (Fig.4 in Wissinger et al. 2024). <sup>\$</sup>The methods used for DNA isolation are designated as follows; A: Automated Bead-based Chemagen; B: salting out and precipitation; C: glass bead-based NEB Monarch; D; column-based QIAGEN (see Methods section); E: undetermined.

### Proband cohort and *LW*/*MW* array composition

The cohort comprised one female and nine male probands. Based on MLPA analysis, seven males harboured three-copy *LW/MW* arrays and two harboured four-copy arrays (Figure 1). Clinical cases (1-5; 9 and 10) carried known or putative disease-associated variants, included to challenge the performance of lrGS analysis for diagnostic purpose, whereas the three remaining probands (Case 6-8) correspond to the human retina donor and retinal organoid samples without previous clinical records on ophthalmic disease or colour vision deficiency, but allowed us to correlate the *LW/MW* genotype with lrRNAseq expression data. Figure 1 depicts the consensus copy identities and order in the arrays inferred from lrGS and conventional genotyping for the ten subjects, including structural variants, rare small variants (missense and indel), spliceogenic exon 3 haplotypes, hybrid genes and presence of a 697-bp insertion within the segmental duplicated sequences (SDIns). Across 33 opsin gene copies from all subjects, we identified 13 distinct exon 3 haplotypes, also distinguishing the synonymous variant c.465C/G beyond the amino-acid nomenclature reported by Paraphase. Hybrid genes were identified in three males: a *LW*/*MW* copy occupied the first position in Case 8, whereas *MW*/*LW* copies were found in second and third positions (Case 3 and 7; respectively). The SDIns was present in every copy in Cases 1, 2 and 5; in a subset of copies in Cases 3, 4, 6, 7, 9 and 10; and absent in Case 8. This variation illustrates SDIns alone cannot establish a copy’s position.

**Fig. 1.**
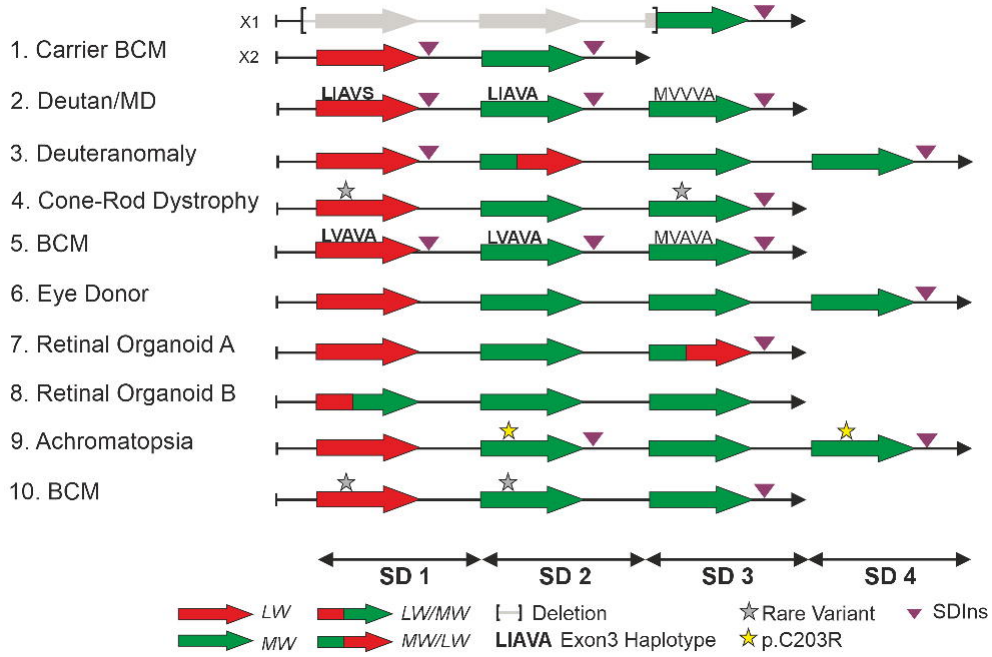
Reconstruction of the LW/MW gene cluster in ten subjects. Schematic representation of the genomic structure of the LW/MW gene cluster of the ten probands included in this study based on the consensus of the custom genotyping protocol (Supp. Fig. S1) and the lrGS data analysis. The clinical phenotypes/diagnosis or carriership is indicated for each case (1-5; 9-10). Human donors (retina tissue; 6 and retinal organoids; 7-8). The number of arrows represent the total copy number and their colouring indicate their identity being an OPN1LW (red arrow), an OPN1MW (green arrows), an OPN1LW/MW hybrid (red-green arrow) or an OPN1MW/LW hybrid gene (green-red arrow). Hybrid genes were defined by paralogue-specific variants in exon 2 and exon 5. The extent of the deletion in Case 1 is marked by brackets. The exon 3 haplotype combinations are depicted above each gene copy for arrays carrying pathogenic haplotypes leading to considerable mis-splicing rates and these are highlighted in bold (LIAVA or other haplotype combinations). Rare variants (small missense and indels) are represented by a grey star. The common p.(C203R) mutation is represented as a yellow star. The extent of individual segmental duplications (SD) forming the opsin gene cluster is represented by SD1, SD2, SD3 and SD4. The presence of a variant 697 bp insertion (SDIns) is depicted as a purple triangle. BCM: Blue Cone Monochromacy, MD: Macular Dystrophy; n.d.: human donors with undetermined colour vision phenotype.

### lrGS-based *LW* and *MW* copy number analysis

The total *LW/MW* copy number (CN) is the sum of *LW* and *MW* gene copies in each array. With Paraphase this is estimated by realigning and phasing against a prototypic opsin gene. Of 28 sequencing/basecalling settings across the ten subjects, 25 agreed with MLPA (Fig. 2a). The three errors were found in STD datasets basecalled with the HAC model (Cases 2, 6 and 9). Case 6 showed the shortest STD N50 (12 kb; Table 1), reflecting fragmentation of the original DNA and lack of sufficient quantity for an alternative preparation. Re-basecalling the same STD datasets using the SUP model resulted in a CN estimate matching with the MLPA results (Fig. 2a). LRL sequencing of Cases 2 and 9 led to correct CN with SUP and HAC. CN was correct for all other cases regardless of read length or basecaller used. These comparisons indicate that N50 read length of ∼20kb is sufficient for HAC-based quantification of three- and four-gene copy arrays, while SUP improves CN estimation when available reads are shorter.

**Fig. 2.**
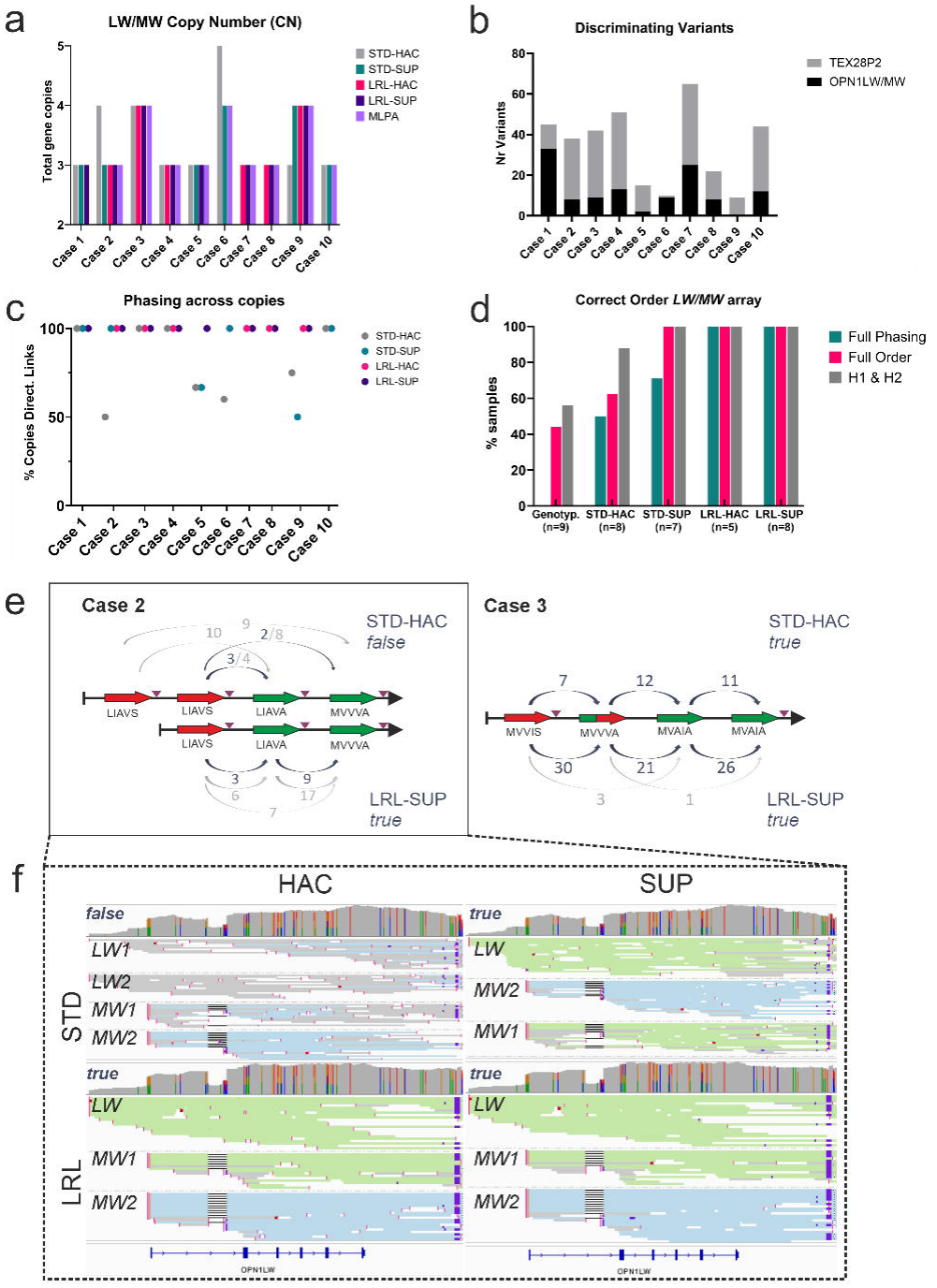
Validation of lrGS approaches for LW/1MW gene cluster reconstruction. a) Total copy number deduced by lrGS of STD and LRL sequencing datasets applying HAC and SUP models in comparison with MLPA results (as part of the genotyping protocol, Supp. Fig. S1). b) Number of discriminating variants between the two most homologous SD copies in each haploid array (except for Case 1 where MW copies from X1 and X2 were considered) are categorized by location in either the *LW/MW* coding and intronic region or in the *TEX28P2* intergenic sequence within each SD copy. c) The proportion of copies for each haploid array (X2 for female Case 1) for which directional links with adjacent copies were used for phasing. d) Percentage arrays correctly reconstructed for each sequencing/analysis approach according to three resolution levels: (1) sufficient to correctly determine the most proximal two copies (haplotype 1 and 2; H1 & H2), (2) the full order and CN in the array is correct and (3) the order is solely deciphered based on direct evidence from phasing links between variants of each adjacent copy. e) Schematic representation of Paraphase phasing links (directional in dark blue and loose in light grey). In Case 2, STD-HAC show contradictory phases whereas direct links in LRL-SUP illustrate consistent phasing. Case 3 with four gene copies shows high number of direct links for both STD and LRL. f) IGV snapshot illustrating phased reads for Case 2 obtained from either STD (15kb) or LRL (21kb) datasets basecalled with HAC or SUP models (against *LW* as reference). Lack of phasing (false) is represented by reads shown in grey (as for STD-HAC) whereas phased reads (true) in the two most proximal gene copies are represented in green (LW and MW1) and the most distal copy (MW2; presumably unexpressed) in blue for the conditions with successful phasing (STD-SUP, LRL-HAC and LRL-SUP).

### Correct phasing of gene copies in relation to informative variants

Correct array reconstruction requires phasing consecutive segmental duplications into their physical order. Overall, performance improved using LRL compared to STD reads and SUP compared to HAC. However, variant density was also a determining factor that constrains phasing. Paralog-specific variants (PSVs) distinguish *LW* from *MW*, whereas phasing additional copies of the same paralog depends on differences between those copies, which may be very sparse, especially between *MW* genes. We therefore counted discriminating variants called between the two most homologous SD units in each array, separating variants within the *LW*/*MW* gene sequence from those in the TEX28P2 intergenic region (Fig. 2b). The scarcity of informative differences was particularly evident in Cases 5 and 9.

Paraphase relies on two types of links: directional links anchor adjacent-copy order and loose links that serve to connect potential phasing paths. We considered full reconstruction directly supported when correctly ordered directional links connected every neighbouring copy based on variants. Most conditions met this criterion (Fig. 2c). With STD reads, improving the basecalling accuracy increased directional links from five to six in Case 2, whereas Case 6 had eight instead of nine links but those covered every copy (Fig. 2b–c; Supp. Fig. S3). Cases 2 and 6 could not be reliably phased with STD-HAC, consistent with their erroneous CN estimates. For Cases 5 and 9, STD-SUP did not produce directional links across every neighbouring copy, even though CN was correctly estimated. Here the paucity and spacing of discriminating variants has a direct impact limiting the establishment of phasing links. Nevertheless, the full array reconstructions inferred by Paraphase were correct when directional and loose links were considered together (Supp. Fig. S3).

### *LW* and *MW* relative order in the array

We classified the resolution of array ordering at three levels: (1) correct contiguity of the first and second copy which carry the most clinically relevant haplotypes, regardless of CN or distal order being uncertain, (2) correct CN and complete order in the array, permitting inference of adjacency through loose links; and (3) full reconstruction solely by means of variant-supported directional links bridging every adjacent copy. Compared with the custom genotyping approach, lrGS increased our ability to position copies containing putative pathogenic variants. SUP basecaling improved gene copy ordering for STD, reaching full order reconstruction for 71% of the samples and 100% when loose links are allowed to deduce adjacent copies (STD_HAC and STD_SUP, respectively; Fig. 2d and Supp. Fig. S3). LRL resulted in 100% accurate and full reconstruction regardless of the basecalling method used (LRL_HAC and LRL_SUP; Fig. 2d).

### Manual inspection of phasing failures

Paraphase reports phasing success with a ‘true’ or ‘false’ tag. Every correctly phased array was labelled ‘true’, but Case 6 and Case 9 were incorrectly labelled as ‘true’ with STD-HAC despite an unresolved array. In this sense, Paraphase’s self-evaluation achieved a positive predictive value (precision) of 71.4% for this setting. The only ‘false’ call, in Case 2, was correctly categorized as failure. No correctly phased array was labelled ‘false’. Inspection of phasing links clarified these outcomes (Fig. 2e; Supp. Fig. S3). In Case 9 the first three copies were correctly phased explaining a “true” tag whereas CN was underestimated. In Case 6, the third and fourth copies lacked connections while CN was overestimated leading to a non-fully reconstructed array. The ‘true’ label may reflect correct directional linking of the first two copies. Case 2 likewise contained very few differences between *MW* genes. Under STD-HAC, contradictory links were found connecting simultaneously *LW*-LIAVS to both distal copies; the second *MW*-LIAVA copy and to the third *MW*-MVVVA copy, instead of correctly connecting *MW*-LIAVA to a unique distal *MW*-MVVVA copy. However, the correct phasing was recovered with LRL-SUP (Fig. 2e). In contrast, Case 3 had sufficient direct links under STD and LRL to connect a second-position *MW*/*LW* hybrid with both neighbours in its four-copy array. (Fig. 2e). IGV visualisation of Case 2 corroborated successful phasing for STD-SUP, LRL-HAC and LRL-SUP, showing the two most proximal phased copies separately from further downstream non-expressed copies, whereas STD-HAC produced unphased grey reads and incorrect copy assignments (Fig. 2f). Thus, our data show that HAC generally requires N50 near or above 20 kb for three- and four-copy arrays, while SUP is preferable when DNA quality or quantity precludes LRL preparation.

### Interpretation of *LW/MW* medically relevant variants upon array reconstruction

**Case 1** was a female carrier of a heterozygous deletion. Structural variant analysis detected an apparent 1,106-bp deletion involving exon 1 of the proximal gene copy when aligned to the reference. Only upon Paraphase, the three copies could be differentiated and assigned to each X-chromosome (Fig. 1). The X2 chromosome carries an intact 2-copy gene array with an LW copy followed by a single MW copy (purple reads; Fig. 3a). On X1, only a single truncated *MW* copy lacking exon 1 remained (green reads; Fig. 3a) as a result of a 114,442-bp deletion with its centromeric breakpoint located between the LCR and *LW* and the telomeric breakpoint in intron 1 of an MW copy (here MW3). While the LCR remains intact, the deletion encompasses the loss of LW, MW1, MW2 and parts of the MW3 copy. The resolved del(*LW*-MW1-MW2-pMW3) is consistent with the previously reported findings for this family; SVar30 in Fig.2 of our publication [6]. All lrGS settings led to the same outcome.

**Fig. 3.**
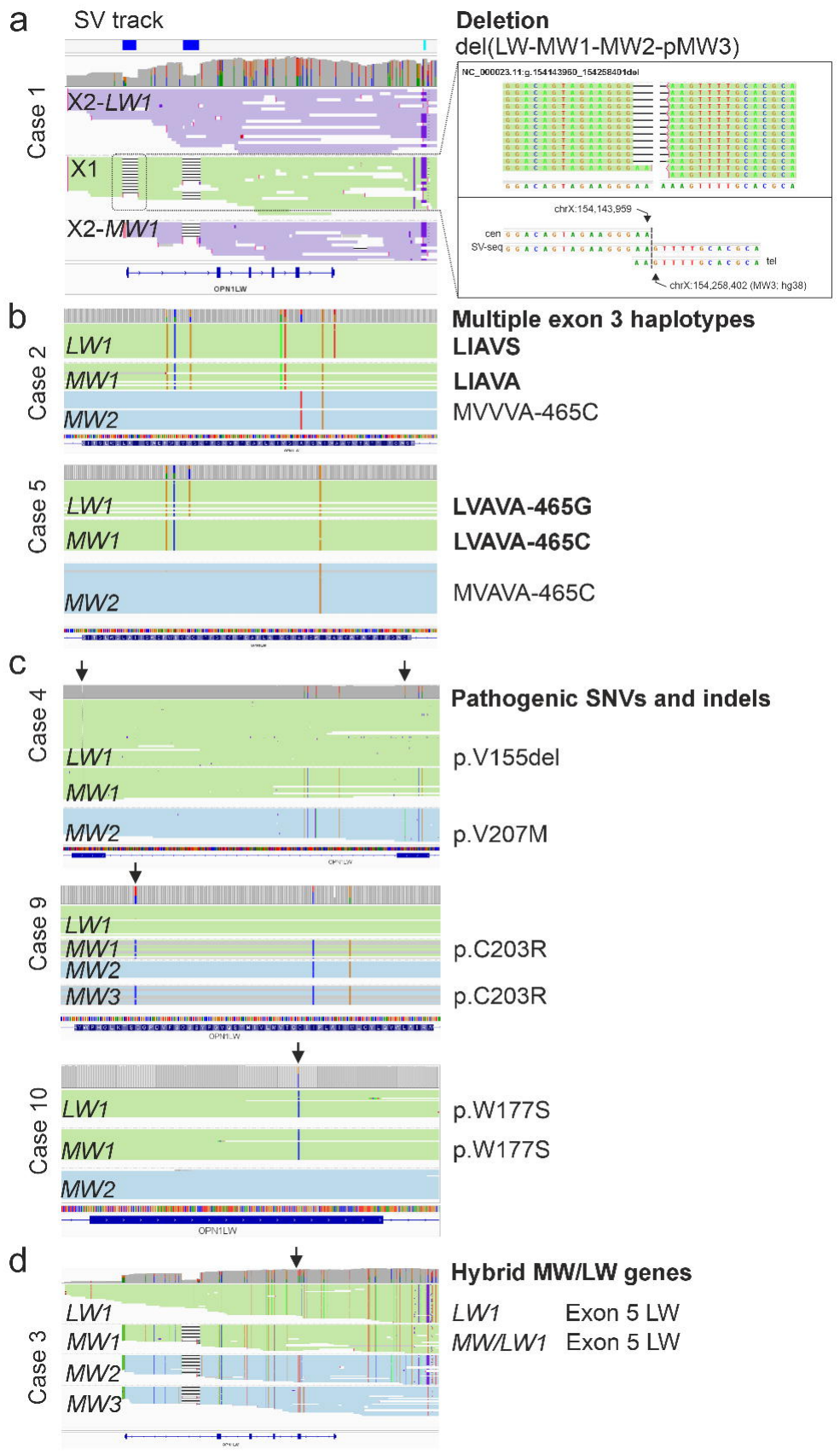
Detection of deleterious variants in the LW/MW gene cluster. a) Structural variants analysis of lrGS detected a heterozygous deletion in a female carrier for BCM (Case 1). Phasing collapsed the deletion to a single SD whereas - compared to hg38 as reference - the deletion encompasses the first three gene copies (LW, MW1 and MW2) and parts of MW3. Reads from the deletion-harbouring allele are phased (MW copy at X1; green) including a closeup view of the breakpoints (right) and differentiated from the second allele carrying a single LW and MW, respectively (X2; purple). b) closeup view of exon 3 haplotypes with spliceogenic haplotypes (highlighted in bold) identified within the phased gene copies. Top: LIAVS haplotype in the most centromeric copy (LW), and LIAVA in the adjacent first (MW1) of two MW copies in Case 2 clinically diagnosed with deuteranopia and macular dystrophy. Bottom: Spliceogenic LVAVA haplotypes (LVAVA-465G and LVAVA-465C, differing by a silent variant at c.465 were identified in the two most proximal copies (LW1 and MW1) of Case 5 compatible with the clinical diagnosis of BCM. c) Pathogenic small variants. Top: Phasing shows the indel p.V155del is located in the most proximal *LW* copy whereas the missense p.V207M is located in the presumably non-expressed third gene copy (MW2) in the cluster of Case 4, diagnosed with Cone-Rod Dystrophy. Middle: phasing shows that the pathogenic mutation p.C203R is located in the MW1 and the MW3 copy (presumably non-expressed) in Case 9. Bottom: the putative pathogenic rare missense variant p.W177S is present in the LW and the MW1 gene copy. d) Hybrid genes were detected in Cases 3, 7 and 8. In Case 3, phasing enabled to place the hybrid MW/LW gene at the second position as well as revealing the amino acid residues contributing to the altered absorption spectrum of the derived photopigment, consistent with deuteranomaly.

**Case 2** was a male with macular dystrophy and deutan colour vision deficiency. His three-copy array carried distinct exon 3 haplotype. Two of them (LIAVA, LIAVS) have been shown to cause splicing defects, whereas the third haplotype (MVVVA) is splicing competent (10). Because pathogenicity depends on whether the spliceogenic copies occupy positions expressed in cones, establishing their order was decisive for proper diagnostics. With suitable settings, lrGS phased the complete array and placed *LW*-LIAVS first, *MW*-LIAVA second and *MW*-MVVVA third (Fig. 2e–f; Fig. 3b), consistent with the observed clinical phenotype.

**Case 3** was a male subject with deuteranomaly carrying a four-copy *LW*/*MW* array. MLPA had indicated an *MW*/*LW* hybrid gene but conventional genotyping could not determine its position. lrGS phasing placed this hybrid gene second in the array, with its recombination breakpoint between exons 4 and 5. This is consistent with and explains the deutan deficiency. The position of the two SDIns at the most proximal and most distal copies is consistent with our previous results from genotyping and a custom assembly analysis with Cas9-based enriched ultra-long reads [15], illustrates successful phasing in a structurally complex four-copy array.

**Case 4** was a male with cone-rod dystrophy and a three-copy array comprising two likely pathogenic variants in individual copies: an in-frame deletion (c.463_465del;p.V155del) in exon 3 and a missense variant (c.619G>A;p.V207M) in exon 4. Phasing the copies revealed that p.V155del occupies the most proximal gene copy in the array (an *LW*), and p.V207M the third, most terminal *MW* copy (Fig. 3c). This genotype implies a protan deficiency or Bornholm Eye Disease [22] but cannot account for the degenerative retinal phenotype. Investigation of the full lrGS dataset for variants associated with HP:0000548 detected a pathogenic, Class 5, in-frame 3-bp deletion (chrX:46837109-46837111 CTT>-; Clinvar 437942) in RP2, explaining the degenerative phenotype.

**Case 5** was a male with BCM harbouring a total of three copies, each carrying a different exon 3 haplotype. Phasing placed the disease-associated LVAVA-465G and LVAVA-465C haplotypes in the first and second copies, respectively, establishing a genotype consistent with BCM (Fig. 3b). Notably, the second and third copy differed by only two variants within the coding and intronic sequences, all other discriminating variants lay ∼20kb further distal within the intergenic region (Fig. 2b). This scarcity of variants yielded very few directional links with the STD dataset. Nevertheless, a single direct link between the first and second copies (Supp. Fig. S3) sufficed to establish the clinically critical order (Fig. 2c-d). Nearly doubling the N50 with LRL phased more variants allowing to bridge the second and third copies, supporting full array reconstruction.

**Case 9** was a male diagnosed with achromatopsia; a condition clinically similar to BCM. His four-copy array carried the pathogenic p.C203R mutation in two copies whose positions were previously unknown. All lrGS settings resulted in correct CN, and phasing locate the p.C203R mutation in the second and fourth copy, respectively (Fig. 2a; Fig. 3c). The discriminating variants among the three *MW* copies is remarkably low (Fig. 2b) and directional links between every adjacent copy were obtained only with LRL (Fig. 2c-d; Supp. Fig. S3). The observed opsin genotype is compatible with a deutan type of dyschromatopsia but not achromatopsia. Previous srGS had revealed two heterozygous class 5 variants, c.827A>G;p.N276S and c.1641C>A;p.F547L, in *CNGA3*. Segregation analysis was not possible in this family and thus, their presence in *cis* or *trans* remained undetermined. lrGS now also enabled phasing of the *CNGA3* variants and demonstrated independent allelic variants. The achromatopsia phenotype in this proband is rather most likely due to the *CNGA3* mutations.

**Case 10** was a male with BCM carrying a three-copy *LW*/*MW* array. A novel, rare and likely deleterious missense variant (c.530G>C;p.W177S) was detected in a subset of copies. STD lrGS with an N50 of 15kb sufficed to phase the copies and revealed that the mutation occupies the first (LW) and the second (MW1) copies (Fig. 3c; bottom), an order fully compatible with the clinical phenotype.

### Genotyping and Expression analysis in human retina and retinal organoids

In the post-mortem human retina donor (**Case 6**), SUP lrGS revealed a four-copy array with one *LW* followed by three distinguishable *MW* copies. The *MW* gene copies differed from each other by a single synonymous change at two coding sites (c.465C/G:p.V155= and c.849C/A:p.P283=; Fig.4), enabling full-length RNA reads to be assigned to individual copies. From ∼8,000 reads, we observed a relative expression ratio of 7.0:3.0:0.2:0.1 (LW1:MW1:MW2:MW3), ordered by its position in the array given by Paraphase with lrGS data (Fig. 4). Thus, *MW* transcripts were almost exclusively derived from the first, most centromeric copy among the three MW copies.

**Fig. 4.**
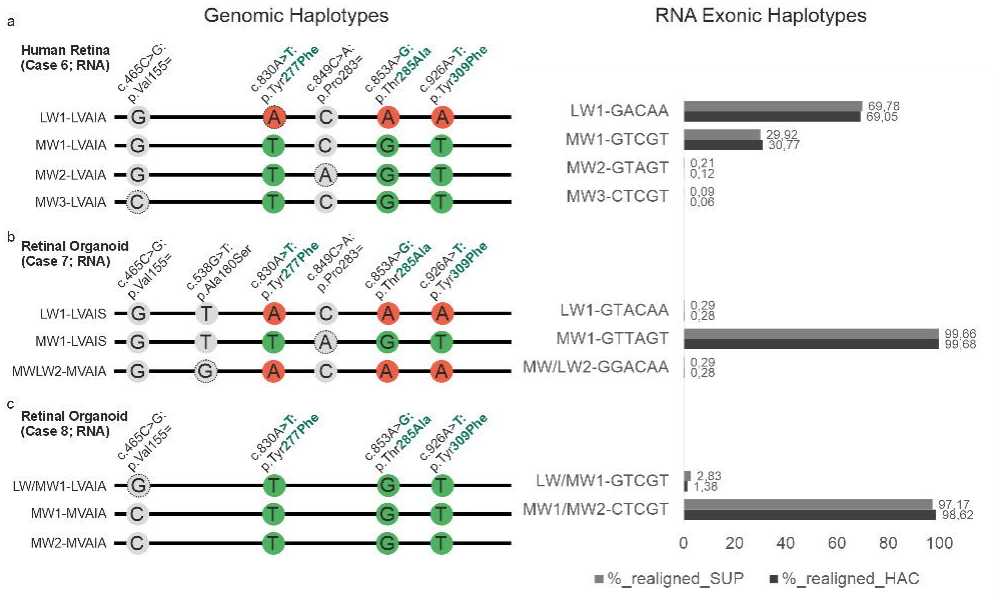
Expression of LW and MW gene copies in human retina and retinal organoids. Only full-length transcripts with all 6 exons were considered. Exonic haplotypes including variants in exon 3 and exon 5 for each gene copy and its position in the respective gene array for cases 6-8 are shown. Paralogous specific variants (PSVs) contributing to the absorption spectrum of the photopigment are coloured in red (LW) and green (MW), respectively. a) For the human retina donor sample (Case 6), differentiating PSVs were at c.830, c.853 and c.926. Additional differentiating variants are showed with dashed circles (c.465 and c.849). Transcripts read counts from two methods were used taking into account the haplotypes present in the genome as defined by lrGS and custom genotyping approach (95.6-96.3% of the total reads for HAC and 92-94.3% for SUP). For the retina sample 8203/7568 (HAC/SUP) reads were used. These could be assigned to the gene copies based on three observed transcript haplotypes and resulted in a relative expression of ∼70% of transcripts from LW, 30% from the MW1 gene copy and <0.2 % from the MW2 gene copy. Transcript reads <0.1 % were derived from the most distal MW3 gene copy. b) and c) For retinal organoids the total number of full-length transcript reads mapping to the LW/MW locus were 2165/2050 (HAC/SUP) and 434/389 (HAC/SUP) for Case 7 and 8, respectively. In Case 7, two differentiating variants allowed to discern the origin of transcripts with almost all transcribed from the MW1 (99.7%) and very few reads derived from the LW gene which occupies the first position in the gene cluster. In case 8, only a single differentiating variant allowed splitting the reads originating from the most proximal gene (a LW/MW hybrid gene) which is barely expressed (2.8%), and any of the downstream OPN1MW transcripts (97.2% of reads) with identical cDNA sequence that could not be differentiated.

**Cases 7** and **8**, both male retinal organoid donors harboured three-copy arrays. Phasing determined that Case 7 had an *LW* followed by an intact *MW* copy and a terminal *MW/LW* hybrid gene, whereas Case 8 had an *LW/MW* hybrid gene occupying the most proximal position in the array followed by two intact *MW* copies. In both organoids we detected spurious expression (fewer than 3% of all *LW* and *MW* transcripts) of the most proximal copy. In Case 7, three coding differences distinguished *MW1* from the terminal *MW/LW2* hybrid and enabled assignment of lrRNAseq to transcripts, revealing predominant expression of the MW1 copy located in the second position. In Case 8, lack of coding sequence differences between the two MW copies precludes to define the origin of the MW transcripts reads.

## Discussion

Although the potential of lrGS for variant detection in clinical genetics is widely acknowledged, its added value remains difficult to delineate in breadth. Typically, detection rates are compared with those from short-read genome or exome sequencing [23]. For long tandem repeat loci such as the opsin cluster, short reads provide nearly no copy-specific information, hence implying superiority of long reads. However, the reliability and robustness of lrGS *per se* in these challenging regions still require systematic evaluation, including both the methodology and the associated analytical approaches. Therefore, we aimed to validate our ONT-based lrGS workflow, including technical and analytical modifications, against expert-established conventional genotyping, which is the gold-standard for the respective disorders or gene loci.

We evaluated the feasibility of non-targeted ONT lrGS to resolve the *LW/MW* gene cluster in a selection of probands harbouring different structural or single nucleotide variants in one or a subset of the multiple gene copies. Given the SD unit size of almost 40 kb, random distributed reads from a standard ∼15-kb library may not ensure bridging successive copies and routine reference mapping can collapse homologous sequences. We therefore evaluated the utility of lrGS datasets with different N50 read lengths (range 12 kb to 41 kb) combined with a data analysis approach that relies on mapping repetitive reads to a single reference SD unit, the separation of individual copies by variant-based phasing, as well as ordering of copies by phased links between copies. Importantly, this strategy used the same LSK library chemistry and PromethION 24 platform as our in-house routine lrGS workflow, facilitating implementation in clinical and research settings without locus-specific enrichment. Longer reads did not compromise average genome-wide or *LW*/*MW* loci read depth. Our study provides guidance on the minimum N50 read length requirements (∼20 kb) to achieve proper reconstruction of the herein evaluated complex gene arrays. However, read length did not determine phasing capability alone but this was also dependent on CN, the presence of paralog-specific and individual variants, and the distance between informative sites. Given the importance of variant calls for phasing, we evaluated both HAC and SUP basecaller models. Greater per-base accuracy improved CN estimation and copy ordering, particularly when N50 dropped below 20 kb.

The phasing approach reconstructed complete gene-copy order in five cases with multiple *MW* copies (2, 3, 5, 9 and 10) that conventional genotyping could not fully resolve. In Case 2, lrGS with phased reads directly confirmed the previously inferred placement and relative order of two different exon 3 haplotypes in the first two copies based on phenotype correlation with their respective different spliceogenic effects [4]. Reconstruction of female allelic LW/MW gene arrays and the detection of deletions or structural variants is even more challenging. In Case 1, prior confirmation of BCM carriership had relied on a diagnostic PCR designed from known deletion breakpoints. Instead, lrGS unbiasedly detected the heterozygous deletion and decipher the composition of the allelic *LW/MW* arrays in this female combining structural variant calling with Paraphase. In two probands we demonstrated the unbiased added value of lrGS to exclude an underlying molecular etiology associated with *LW/MW* genotypes which are difficult to resolve and interpret. In Case 4, we highlight the valid *LW/MW* array reconstruction which allowed to exclude a *LW/MW* array genotype with two potentially deleterious variants underlying cone-rod dystrophy while enabling the detection of a disease-causing variant in *RP2*, another X-linked retinopathy gene. Differential diagnosis of the molecular etiology had proved even more challenging in Case 9. lrGS simultaneously detected and phased the two *CNGA3* variants causal for achromatopsia and enabled to evaluate the role of the known pathogenic p.C203R mutation present in two of the four copies. By demonstrating that one of the p.C203R-bearing copies occupies the third position in the fully phased *LW/MW* array, lrGS allowed to exclude a BCM-linked genotype. Finally, phasing enabled to locate the novel, likely disease-causing missense variant p.W177S to the two first consecutive copies in Case 10. Indeed, this residue is highly conserved and another amino acid substitution at this position, p.W177R, in both the *LW* and *MW* copies has been associated with X-linked cone dystrophy and functionally proven to impair opsin folding [8].

The post-mortem retina sample (Case 6) emphasised the influence of starting DNA quality. The N50 read length was notably shorter which challenged the phasing capability in one of the largest arrays. Despite low number of phasing links, SUP enabled correct reconstruction of all four copies. Copy-specific *MW* transcript haplotypes in the lrRNAseq dataset independently supported their order, whereas conventional genotyping could not assign the few distinguishing variants between MW copies into ordered copies (e.g. the c.849C>A variant between MW1 and MW2).

Agreement between lrGS and custom SDIns genotyping also showed that the polymorphic 697-bp insertion is not specific to terminal copies, corroborating the shortcoming of an earlier custom LD-PCR HiFi sequencing approach [14, 15]. lrGS provided not only the total number of SDIns but also their individual copy positions. Chen and colleagues recently used genome-wide PacBio HiFi sequencing and Paraphase to profile highly similar paralogous genes, including the *LW*/*MW* gene cluster [16]. Their study focused on population samples of limited clinical relevance mainly generated in the dedicated research environment of genome reference consortia (Human Pangenome Reference Consortium, UK 100,000 Genomes). Their emphasis was population copy-number variability and variant alleles in two copies of the *LW/MW* arrays. By contrast, we compared ONT-based lrGS with the established specialised genotyping and provide an in-depth assessment for a variety of clinically relevant genotypes in probands with three- and four-copy arrays including hybrid genes and copies with very limited sequence differences. Moreover, we addressed the feasibility of lrGS on everyday samples and DNA extracted using several protocols and, in some cases, stored for up to 17 years. A recent study evaluated the utility of Paraphase for seven clinically relevant paralogous loci yet did not include *LW/MW*-associated cases [24]. We demonstrated for the first time the usefulness and conditions of the phasing approach to reconstruct the *LW/MW* gene cluster in clinical cases with ONT. Our validation focused mainly on resolving haploid X-chromosomes in males for whom *LW/MW*-linked conditions are of foremost clinical relevance. Resolving two allelic *LW/MW* loci in females is more intricate at the same sequencing metrics. Nevertheless, we validated the adequacy of lrGS phasing allelic chromosome-specific arrays in a female even in the presence of a major rearrangement.

To the best of our knowledge, this is the first time that lrRNA full-length sequencing has been applied to study cone opsin gene expression in human retina. The high depth full-length transcript data allowed differentiating between those expressed either in L or M cone cell-types and supported the model of graded expression of *LW/MW* copies with increasing distance from LCR in retinal tissue. This is consistent with prior analysis of RT-PCR amplified retinal transcript fragments [12, 13] potentially explained by the chromatin loop model proposed by Peng and Chen [25]. In contrast, distinguishing *LW* and *MW* by 3′ gene expression short-read single-cell RNA sequencing has previously proven impossible in human retina [26] and retinal organoid studies commonly pool *LW*/*MW* transcript or immunostaining signals as markers of cone photoreceptors rather than providing an individual red and green cone cell type analysis [27]

Our lrRNAseq analysis establishes a proof of principle for distinguishing *LW* and *MW* transcripts in retinal organoids. While the strong relative excess of *MW*-derived transcripts in organoids differed from the *postmortem* human retina, these results are in line with reports that show that relative expression of *LW and MW* and specifically a strong bias for *MW* expression in retinal organoids are controlled by retinoic acid signalling through activation of regulatory elements in its promoter, the applied differentiation and culturing protocol as well as the maturity/age [28]. The following hypothesis on regulatory mechanisms could be deduced from our proof-of-concept study: (i) suppression of *LW* expression in organoids is rather ruled by its promoter/regulatory sequences or the proximal position in the array than by the gene’s coding sequence (e.g. suppression of the *LW/MW* hybrid gene in Case 8) and (ii) in multiple MW-copy arrays, expression is restricted to the most centromeric copy of its kind even when upstream *LW* expression is suppressed, as in Case 7. Further studies using bulk or single-cell lrRNAseq could distinguish red and green cone opsin expression more accurately across retinal organoids differentiation protocols.

## Conclusions

Our study demonstrates the suitability and the practical utility of lrGS as a first-line diagnostic tool for analyzing the *LW/MW*-linked phenotypic spectrum, extending its role beyond a mere confirmatory follow-up test. We provide practical guidelines for the quality standards and procedural requirements of both wet-lab and bioinformatic workflows, illustrated through challenging case studies spanning different variant categories that pose a conundrum for multifaceted interpretation. Additionally, we introduce a proof-of-concept framework for applying lrRNAseq to retinal tissue and organoid research, with potential applications for studying expression patterns in paralogous genes and gene-pseudogene loci.

## Data Availability

All data produced in the present study are available upon reasonable request to the authors

## Abbreviations

lrGS: long-read genome sequencing
LW: long wavelength sensitive
MW: middle wavelength sensitive
LCR: locus control region
ONT: Oxford Nanopore Technologies
LD PCR: long-distance PCR
BCM: Blue Cone Monochromacy
STD: Standard read length
LRL: longer read lengths
HAC: high accuracy basecalling
SUP: super high accuracy basecalling
IGV: Integrative Genome Viewer
STS: sequence tagged site
MLPA: Multiplex Ligation-Dependent Probe Amplification
SD: segmental duplication
CN: copy number
lrRNA: long-read RNA sequencing
PSVs: paralog specific variants

## Declarations

## Ethics approval and consent to participate

This study adhered to the tenets of the Declaration of Helsinki and consent by all subjects participating in this study. All procedures were also performed in accordance with protocols that were approved by the Institutional Review Board (Ethics Board of the Medical Faculty, Eberhard Karls University Tübingen (project no. 254/2024BO2, 678/2017BO2, body donor retina: 237/2007BO1, 156/2024BO1).

## Availability of data and materials

The datasets discussed in this article are not immediately accessible due to ethical and privacy constraints but are available from the corresponding author on reasonable request.

## License

This work used Paraphase version 3.2.1, which is licensed under the BSD-3-Clause License.

## Authors’ contributions

Conceptualization: BW and SO. Sample collection: BW and KA. Custom genotyping: BB and BW. Library preparation and sequencing: EB-A. Bioinformatic data analysis: CG and JA. Interpretation of data: BW, BB and EB-A. Clinical interpretation and phenotype: EB-A and BW. Compilation of results: EB-A and BW. Writing of first draft. EB-A. Figures: EB-A. All authors read and approved the final manuscript.

## Acknowledgements

We thank all participants in the study. We thank for the excellent technical assistance of Noella Theresa Ansorge and Hanna Hartung, Leon Barut for patient recruitment, and Dr. Susanne Kohl for the management and maintenance of the RetDis biobank and database. We acknowledge the development of the tool Paraphase v3.2.1 (Pacific Biosciences, 2022).

