## Supplementary Material for "Utility of clinical nanopore long-read whole-genome sequencing for resolving complex genotypes at the *OPN1LW/OPN1MW* paralogous gene cluster"

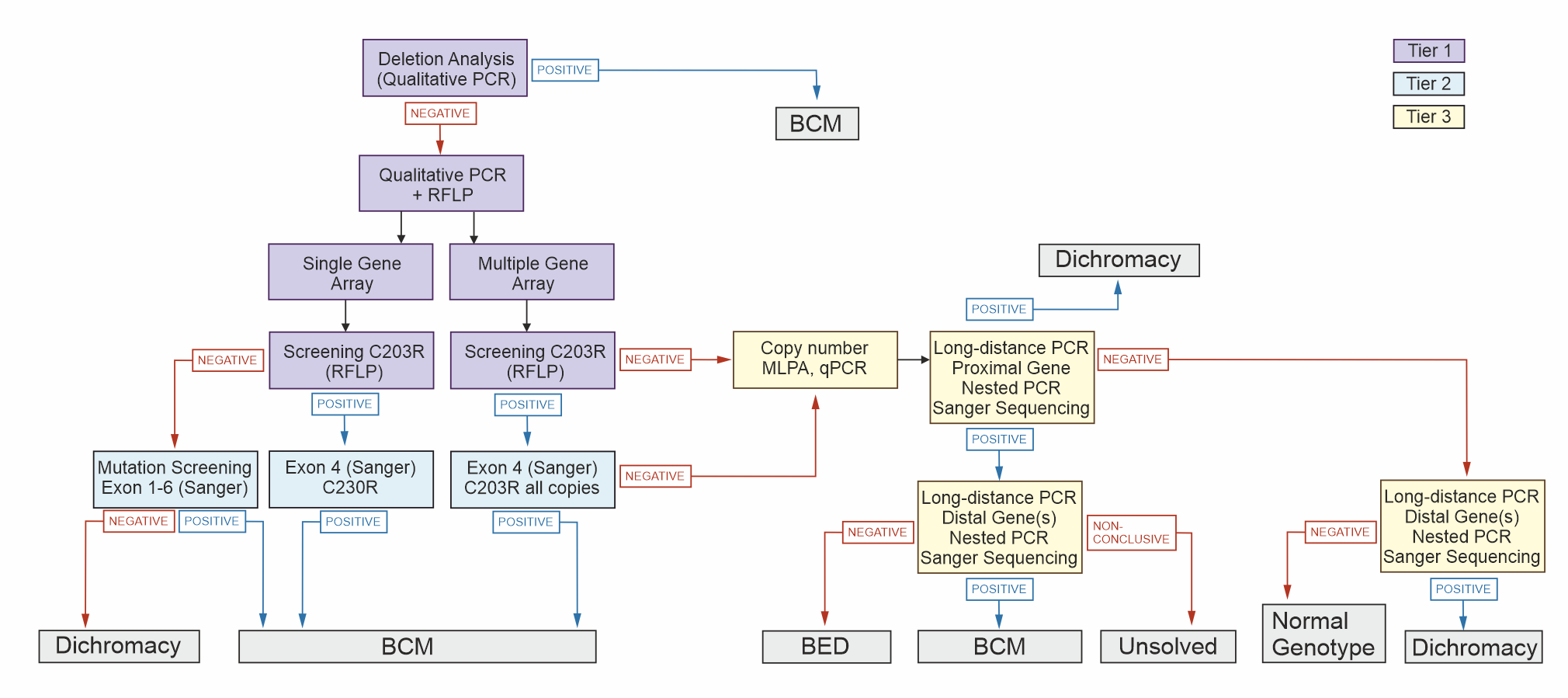

**Supplementary Figure S1. Flowchart with decision tree of the current expert-based custom protocol for genotyping
of the *LW/MW* gene cluster in male probands.**

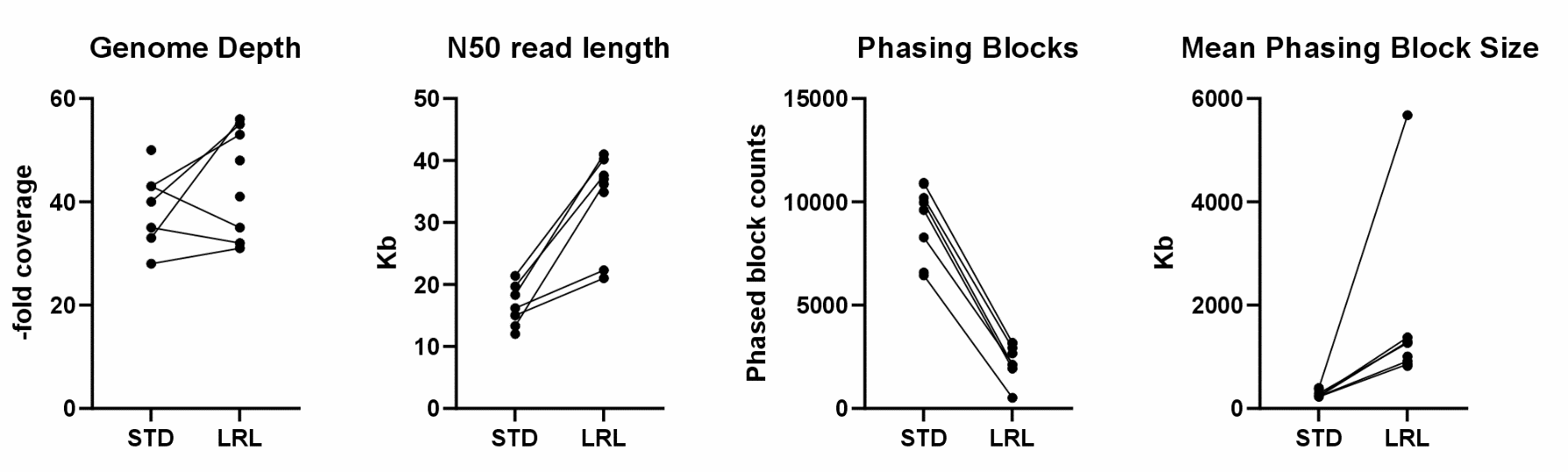

**Supplementary Figure S2. Comparison of genomic quality parameters of STD vs LRL runs (n=16).**
The genome depth and N50 read length for standard and LRL read length methods is shown along the genome-wide phased block count and mean size of phased block.

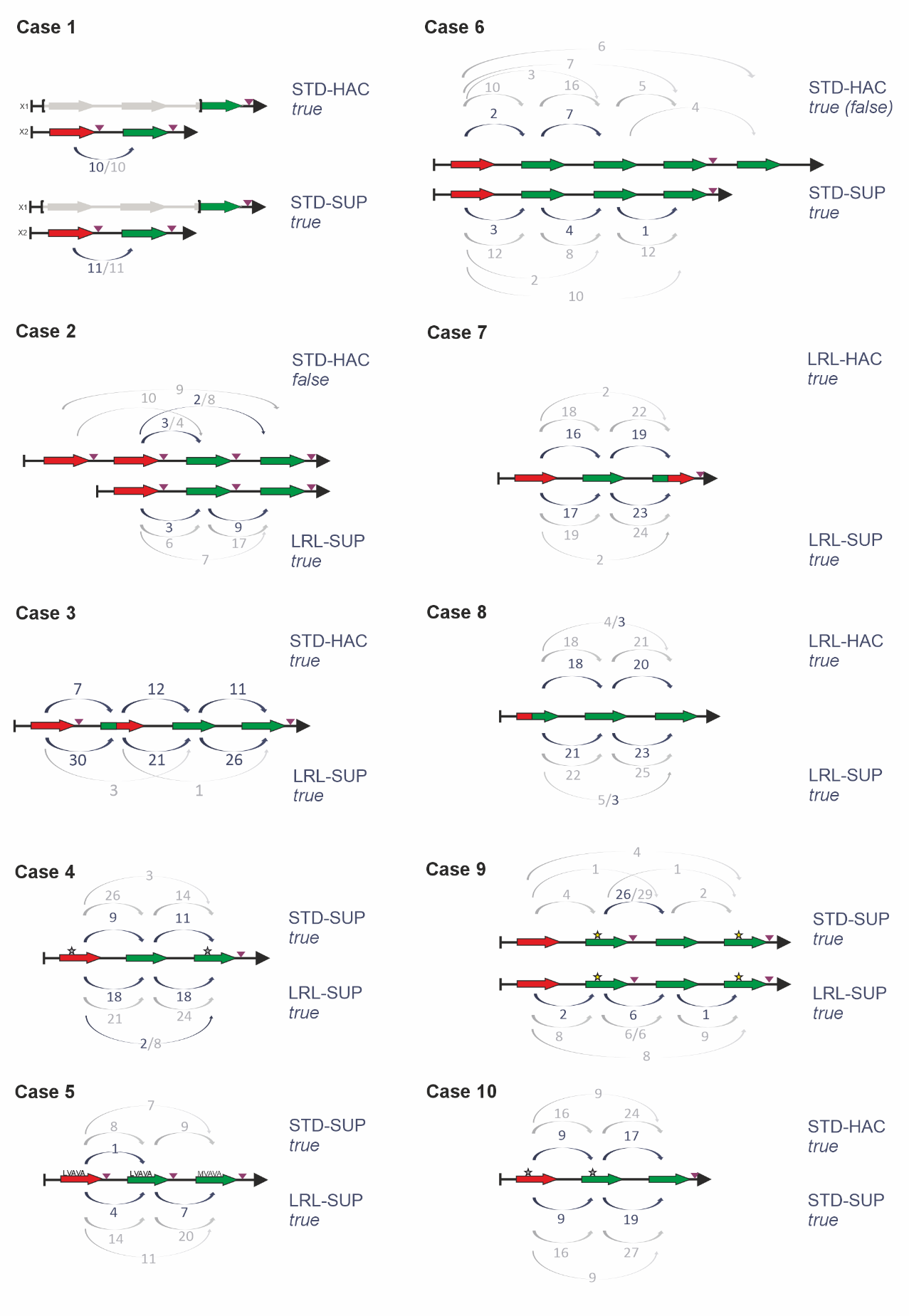

**Supplementary Figure S3. Schematic representation of Paraphase phasing links for the ten probands.** Manual inspection of phasing links (directional in dark blue arcs and loose in light grey arcs) produced depending on sequencing/basecalling approaches compared with upper and bottom arcs for each array.
